# Evaluation and impact assessment of antimicrobial stewardship tools for secondary care (hospitals) in the United Kingdom

**DOI:** 10.64898/2026.12.22.26371294

**Authors:** Bee Yean Ng, Rachel Berry, Damilola Olaoye, Shannon Guild, Claire Brandish, Orlagh Quinn, Sandeep Rai, Diane Ashiru-Oredope

## Abstract

Since 2011, the UK Health Security Agency in collaboration with stakeholders across the four UK nations, has developed twelve evidence-based national tools to support antimicrobial stewardship (AMS) in secondary care (hospitals). This mixed-method study was to determine the impact of these tools and explored the barriers and facilitators to their implementation.

A review of literature was conducted in PubMed, Policy Commons, and in UK-based national reports, guidance, and policy from September 2014 to October 2024; content analysis was undertaken to determine impact. This was followed by an online survey disseminated to AMS specialists in September 2025 assessing tool awareness, usability, deployment, perceived impact, and organisational readiness. Responses were analysed quantitatively and thematically.

The analysis showed evidence of impact in the UK for 11 of the 12 tools and internationally for 4 tools. Tools with the highest impact were the Start Smart-Then Focus (SSTF) Toolkit and the Antibiotic Guardian Campaign, while the National Audit tool and the Peer-to-peer Review Tool showed the least evidence of impact. The survey (n=90) identified patterns suggesting a relationship between awareness, usability, deployment, and perceived impact. The SSTF toolkit, which demonstrated the strongest evidence of impact in the literature review, also performed consistently well across the Tool Awareness (0.717), Tool Usability (0.618), Tool Deployment (0.668), and Tool Perceived Impact (0.482) indices. Respondents with dedicated AMS time had organisational readiness scores approximately 18 percentage points higher than those without dedicated time, aligning with identified themes.

To our knowledge, this is the first collective evaluation of the national hospitals AMS tools. Triangulation of the literature review, survey, and thematic analysis showed that tools with greater visibility and uptake among AMS specialists generally demonstrated stronger evidence of use and impact. This approach provides a practical framework for assessing AMS resources and will inform ongoing updates to national AMS tools.

## Introduction

Antimicrobial Resistance (AMR) is recognised nationally and internationally as a major risk to public health with an estimated 4.71 million deaths associated with AMR and 1.14 million attributable to AMR in 2021 [1–3]. Inappropriate use of antibiotics is a driver, and good antimicrobial stewardship (AMS) is a key factor in mitigating this risk [1, 2].

Recognising the importance, strengthening AMS is one of the key outcomes of the United Kingdom (UK) 5-year AMR National Action Plan and 20-year vision [2, 4]. This includes evidence-based prescribing, timely review and optimising of antimicrobial therapy through a system-based approach [5]. Whilst the national action plan sets the direction, it is the role of the health system and individual healthcare facilities to implement AMS activities to achieve the targets and behaviour interventions. A systematic review of national interventions and policies to optimise antibiotic use in healthcare settings in England showed that the implementation and use of guidance and toolkits have the greatest impact in the hospital setting [6].

Since 2011, the UK Health Security Agency (UKHSA, previously Public Health England), one of the four national public health institutions across the UK has developed evidence-based national tools in combination with stakeholders and through various research-focused methods. These tools are available for implementation in secondary care Trusts (hospitals) in the UK to support their AMS activities. These include tools that are hospital-specific e.g. Start Smart-then focus (SSTF) toolkit, as well as other resources to support AMS across multiple sectors e.g. Antibiotic Guardian (AG) Campaign [7, 8]. In total 12 tools have been developed Table 1.

**Table 1.** Summary of AMS tools.

| Tool/resource | Summary |
|---|---|
| Antibiotic Guardian [8] | This was launched in September 2014 to increase public and healthcare professionals’ engagement and change behaviour towards the rising threat of AMR [9]. The Antibiotic Guardian website offers a range of AMR, AMS and One Health resources designed to engage and support professionals and the public from all sectors |
| Antimicrobial prescribing and stewardship competency framework [10] | The framework can be used by both medical and multi-professional prescribers in any care setting to support the development of their prescribing practice at any point in their professional development in relation to prescribing antimicrobials and embodying stewardship practices. |
| European Antibiotic Awareness Day (EAAD) and World AMR Awareness Week (WAAW) toolkit [11] | The toolkit aims to provide quick and ready-to-use resources to support local World AMR Awareness Week (WAAW) campaigns, including a wide variety of suggestions for engagement with healthcare professionals, patients and members of the public. Material is reviewed and updated annually by the World Antimicrobial Resistance Awareness Week (WAAW) sub-group. |
| England adapted Access, Watch and Reserve (AWaRe) list [12] | An adaptation of the 2017 World Health Organization (WHO) AWaRe index for antibiotics [13] to create a specific index for England. |
| English Surveillance Programme for Antimicrobial Utilisation and Resistance (ESPAUR) report [14] | The report includes national data on antimicrobial prescribing and resistance, antimicrobial stewardship implementation, and awareness activities. Infographics are used to illustrate the data and can be utilised by others for educational purposes. |
| Fingertips AMS portal/data [15] | Fingertips provides access to a wide range of data through the 'AMR local indicators' profile. Local data on a range of indicators can be viewed at the level of National Health Service acute trusts, Clinical Commissioning Groups or general practitioner practices, all of which can be compared with the corresponding aggregate values for England to allow benchmarking [16]. |
| Intravenous to Oral Switch (IVOS) Criteria (adults) [17] | National antimicrobial intravenous-to-oral switch (IVOS) criteria for prompt switching, contains 24 IVOS criteria categorised into 5 sections. This criteria was co-produced through a UK-wide consensus process involving 279 multidisciplinary participants. |
| Intravenous to Oral Switch (IVOS) Criteria (paediatrics) [18] | National criteria for prompt intravenous-to-oral switch (IVOS) of antimicrobials in children and young people, including newborns, contains 29 IVOS criteria categorised into 5 sections. These criteria were co-produced through a UK-wide consensus process involving 170 multidisciplinary participants. |
| National antimicrobial stewardship surveillance system [19] | The AMS surveillance system allowed AMS audit data from National Health Service (NHS) providers in England to be collected centrally. UKHSA, formerly PHE publishes these data openly online, on the Fingertips portal, a national public health data portal. |
| National Audit Tool for hospitals [20] | A patient-level audit tool developed by modified Delphi consensus to assess the appropriateness of antibiotic prescribing in acute NHS hospitals in the UK. |
| Secondary care peer-to-peer review tool [21] | An AMS peer review tool with a plan-do-study-act (PDSA) cycle approach aiming to provide a comprehensive and structured instrument to strengthen an NHS providers antimicrobial stewardship programme. |
| Start Smart then Focus Toolkit [7] | A toolkit designed to aid prescribers of antimicrobials in inpatient care settings to abide by the principles of good antimicrobial stewardship and assist antimicrobial stewardship teams in their activities. |

Knowledge mobilisation is the process of making research accessible, understandable and useful for end users in real-world practice via active collaboration with key stakeholders [22]. Depending on the tools, several knowledge mobilisation activities have been used to disseminate resources such as the UK government website, webinars, promotion through AMS networks, presentation at conferences and journal publication. Most of the tools were openly accessible via the national Public Health Institutes or Gov website except the national audit tool for hospitals and the secondary care peer-to-peer review tool. There has been limited evaluation of their collective use, implementation, and impact hospitals, and limited understanding of the organisational, structural, and behavioural factors that influence their use [6].

The purpose of this study was to use a mixed-method approach to assess the awareness, implementation and impact of these tools and to gain user insights regarding the barriers and facilitators to their implementation. This evaluation will be used to inform ongoing updates to the tools, including whether any of the barriers could be resolved, or whether facilitators to their use could be utilised more widely. It may also inform knowledge mobilisation approaches for future tools and resources.

## Methods

### Study design

This study used a mixed methods design to evaluate the awareness, implementation and impact of national AMS tools developed for hospitals in the UK. The evaluation consisted of an initial literature review and content analysis to allow impact assessment for each tool, followed by an anonymous online survey of AMS specialists. Findings from the documentary evidence and frontline perspective were triangulated, combining evidence from multiple method (methodological triangulation) and data sources (data triangulation).

This evaluation was guided by the Centers for Disease Control and Prevention (CDC) Framework for Program Evaluation, which comprises three cross-cutting actions, five evaluation standards, and six evaluation steps. Collaborative stakeholder engagement, equitable evaluation practices, and the application of learning were embedded throughout the evaluation process. The framework guided the assessment of context, programme description, evaluation design, evidence gathering, interpretation of findings, and action planning [23].

### Literature review and content analysis

An initial literature review was conducted for each AMS tool in October 2024. The literature review covered a 10-year period from September 2014 to October 2024. As the aim was to identify sources explicitly referencing the specified AMS tool, pre-defined search terms were developed and applied throughout Table 2. Searches were undertaken in PubMed for peer-review literature and Policy Commons for grey literature and policy documents. Targeted keyword searches were also conducted across key national sources, including ESPAUR report (2014-2024), UK AMR strategic documents, NHS England secondary care contractual documents and NICE guidance [2, 4, 14, 24, 25]. Documents were identified through the respective organisational websites and searched using the pre-defined terms. Only documents publicly available and searchable at the time of the review were included, and duplicates identified through multiple routes or formats were treated as a single source.

**Table 2.**
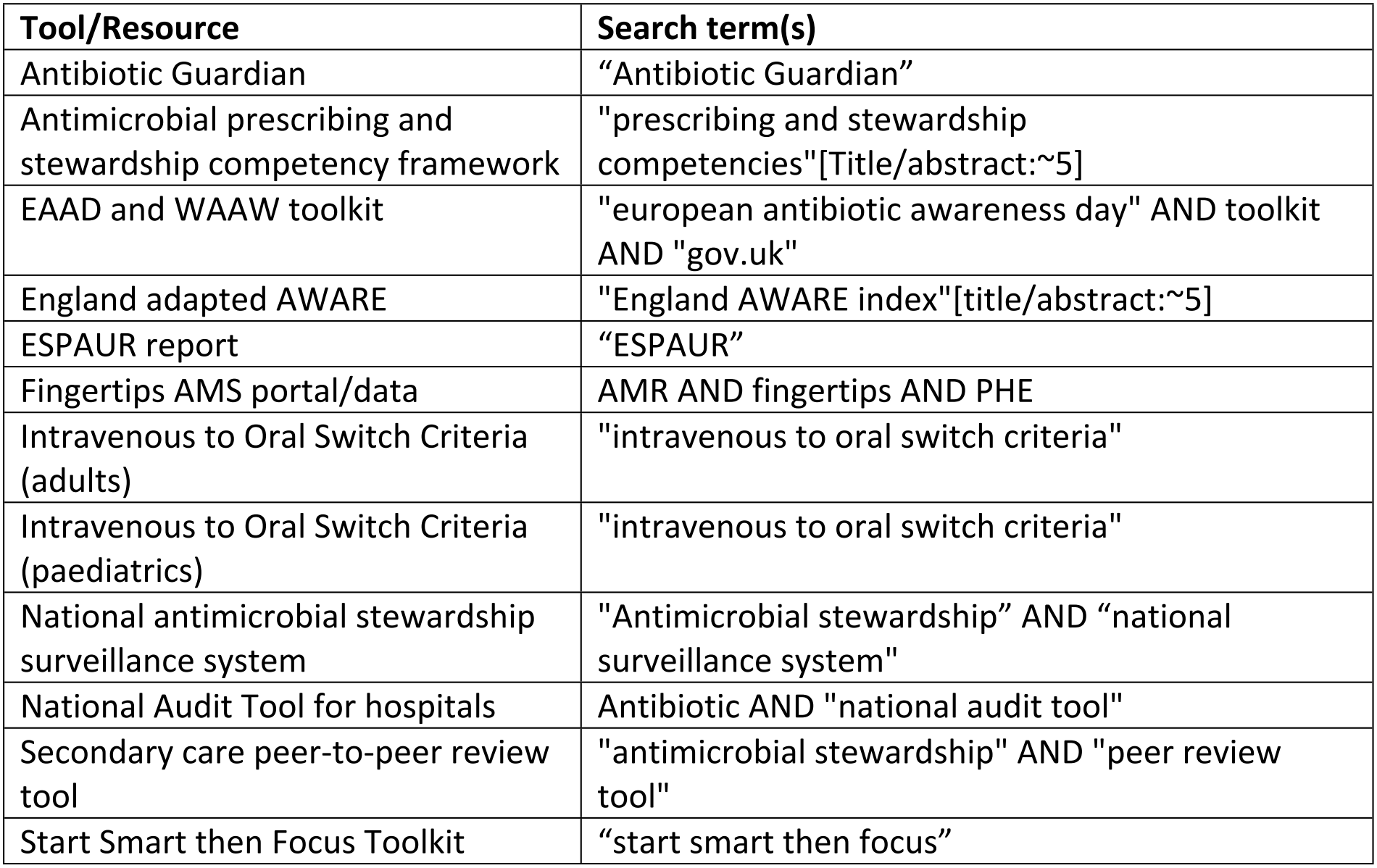
Search terms used for each tool.

All source types were eligible for inclusion for content and impact analysis provided they referenced the specified AMS tool. No language restrictions were applied, and where required website/browser-based translation tools were used to support data extraction. Extracted data included title, date, database, organisation and country, and free-text details describing the context that the AMS tool was mentioned. Search results were imported into an Excel spreadsheet, screened for relevance, and data extracted by one reviewer (RB). The total number of PubMed and Policy Commons records was used to indicate the overall breadth of referencing for each tool. Content analysis of the context of each reference was then used to identify those demonstrating impact of the tool, defined as evidence of influence on AMS practice, or the development of national or international guidance. This impact was categorised as local or hospital-wide, national within England and the wider UK, or international. Website analytics from the host website was also collected (from Oct 2020-Oct 2024) where available.

### Online survey of AMS specialists

An anonymous online survey of AMS specialists was circulated in September 2025. The survey comprising 14 quantitative and free-text questions was developed using the Capability, Opportunity and Motivation Behaviour (COM-B) framework [26]. The revised survey then underwent peer review by AMS specialists representing stakeholder organisations and further revisions were made following feedback from national AMS specialists.

A key amendment was the removal of the National AMS Surveillance System from the list of AMS tools included in the survey. The pilot identified that the National AMS Surveillance System functions primarily as a national surveillance and data collection platform, supporting the monitoring and reporting of AMS activities such as the Commissioning for Quality and Innovation (CQUIN), rather than as a tool recognised or used by frontline AMS specialist [19]. As the survey aimed to gain user insights it was replaced with the Antibiotic Guardian pledges, which was considered more relevant and widely recognised by the target respondents.

The quantitative responses were analysed quantitatively Fig 1 and Table 3.

**Fig 1.**
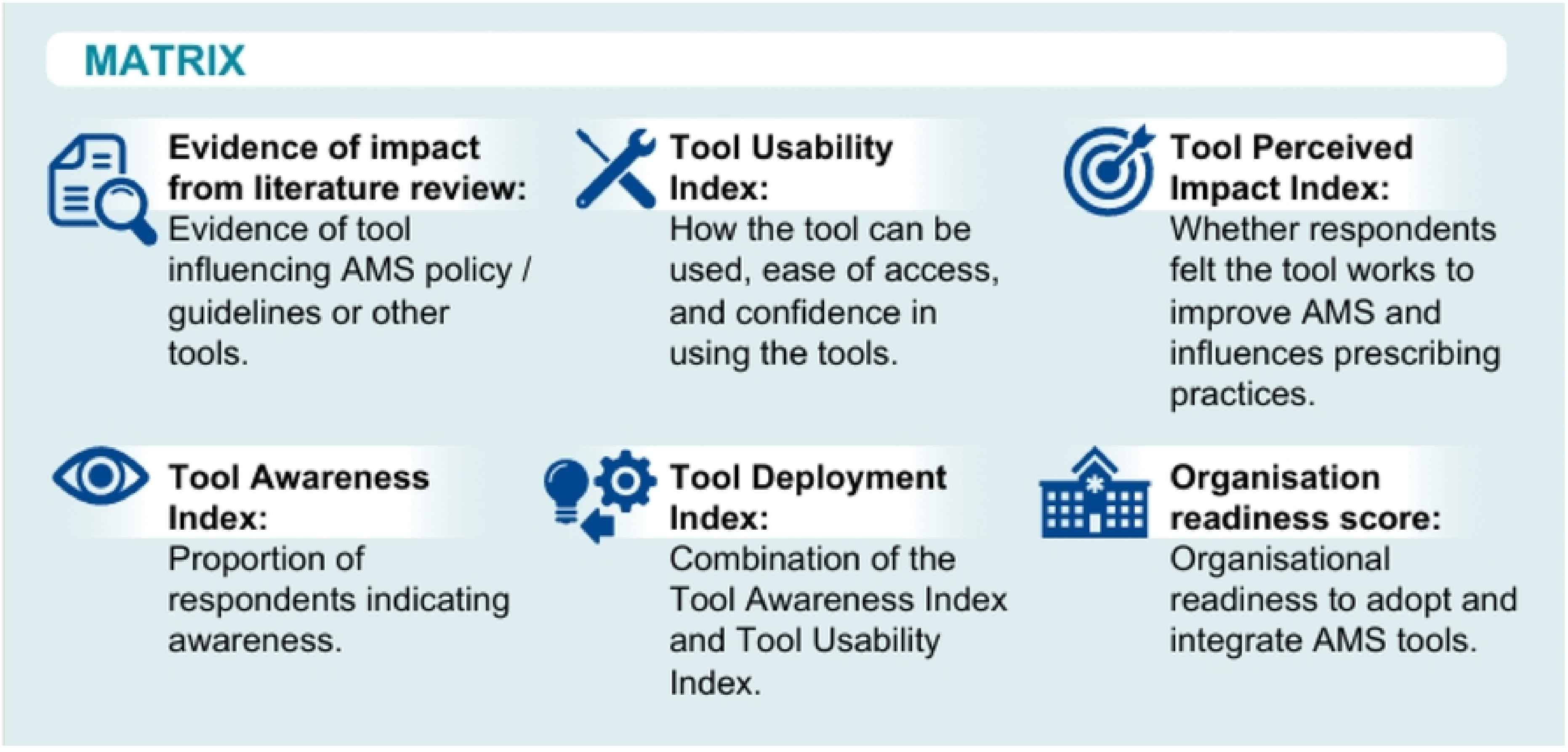
Quantitative measures and indices.

**Table 3.** Summary of measures and indices to quantify awareness, usability, deployment, perceived impact and organisation readiness of the national AMS tools.

| **Indices** | **Summary** |
|---|---|
| Tool Awareness Index (TAI) | The Tool Awareness Index was calculated for each tool as the proportion of respondents indicating awareness (range 0–1), where higher values reflect broader awareness or exposure. Frequency of use was intentionally not incorporated into this index in order to provide a clear, high-level national overview of reach, and to avoid conflating awareness with intensity of use. This approach aligns with implementation science distinctions between intervention reach or exposure and sustained adoption [27]. |
| Tool Usability Index (TUI) | The Tool Usability Index was calculated as the sum of endorsed usability items divided by the total number of applicable items, yielding a score between 0 and 1. Higher scores indicate greater perceived usability and feasibility. This index represents a pragmatic composite measure of perceived usability rather than a formally validated psychometric scale, consistent with prior approaches to measuring implementation outcomes such as acceptability and feasibility [27-29]. |
| Tool Perceived Impact Index (TII) | The Tool Perceived Impact Index was calculated for each tool as the proportion of endorsed impact items (range 0–1). This index reflects respondents’ self-reported perceptions of impact rather than objectively measured prescribing outcomes [28]. |
| Tool Deployment Index (TDI) | The deployment index was calculated as the mean of the Tool Awareness Index and Tool Usability Index, yielding a score between 0 and 1. This composite brings together both exposure to and practical usability, showing not only whether tools are known about, but also whether they can realistically be used in everyday practice, without relying on crude frequency-of-use measures that may be misleading for tools with different intended patterns of use [28, 30]. |
| Organisational readiness | Organisational readiness to adopt and integrate AMS tools was assessed using three Likert-scale items assessing (i) ease of access to AMS tools, (ii) availability of time and resources to use them effectively, and (iii) perceived support from colleagues and senior leadership. These items were conceptualised as capturing distinct but related dimensions of organisational readiness, rather than a single latent construct. The index was calculated separately for each type of organisation [31]. Organisational readiness items were analysed descriptively using medians and interquartile ranges to explore variation within and between organisation types. |

Descriptive statistics were used to summarise implementation and measurement of AMS tools overall and by tool. Where sample size permitted, exploratory subgroup analyses examined differences by organisation type and AMS role (e.g. AMS team with dedicated time versus without). All subgroup analyses were descriptive only and no statistical tests were performed.

Free-text responses were analysed thematically with all of the coded free-text responses independently reviewed by two AMS specialists. This approach was chosen due to its suitability for applied health services research and its capacity to link qualitative insights to predefined evaluation objectives. Analysis followed the framework method through stages of familiarisation, identification of thematic framework, indexing, charting, and interpretation [32]. To enhance analytical rigour, all of the coded free-text responses were independently reviewed by two AMS specialists with any discrepancies discussed and resolved through consensus. Findings were triangulated with quantitative results to support interpretation.

The anonymous online survey is provided in S1 Appendix

Detailed summary of the analysis plan for calculating indices are available in S2 Table.

### Ethics

This study was reviewed and approved by the UK Health Security Agency Research Ethics Governance Group (NR0408). The study involved healthcare professionals responding within the remit of their professional roles, with no incentives or disincentives offered for participation. Participation was voluntary and anonymous, and informed consent was obtained prior to completion of the survey. No patient data were collected and access to the full dataset was restricted to members of the study team based within UKHSA. In accordance with the Health Research Authority (HRA) decision tool, this work was classified as service evaluation and therefore did not require NHS research Ethics Committee (REC) review.

## Results

### Literature review and content analysis

Peer-reviewed publications for development were available for nine of the 12 tools. Website analytics were available for the host website of seven tools, with an average of 71,588 visits in a 4-year period (range 1526 – 407,761). Pubmed publications were identified for 11 or of the 12 tools, and Policy commons articles were identified for eight of the tools, with one tool (the EAAD/WAAW toolkit) excluded from the Policy commons search due to difficulties with the search terms. Eleven of the tools were mentioned in UK-based national reports, guidance, and policy.

Seven tools had evidence of use in hospitals in England and the devolved nations. Eleven tools had evidence of impact in the UK, with the ESPAUR report being specifically named or used in 50 mainstream media news items since 2019. Four tools had evidence of impact internationally.

The tools with most evidence of impact, defined as evidence of the tool influencing national or international AMS policy/guidance or other tools were the Start Smart-Then Focus Toolkit and the Antibiotic Guardian Campaign. The tools with least evidence of impact were the Paediatric IV to Oral Switch checklist (published April 2024), the National Audit Tool for Secondary Care and the Secondary Care Peer-to-peer Review Tool Table 4. Included articles from literature review are available in S3 Table.

**Table 4:** A summary of the literature review and impact assessment. NB: Frequencies are displayed using the darkest to lighter shades corresponding to decreasing rank. N/A: No website available for that resource

| **Tool** | **Date of publication** | **Number of hits on the website 2020-24** | **Number of PubMed papers** | **Number of Policy commons papers** | **Number of articles with evidence of use in hospitals** | **Number of articles with evidence of UK impact (including UK guidance and policy)** | **Number of articles with evidence of international impact** |
|---|---|---|---|---|---|---|---|
| **Antibiotic Guardian** | Nov-14 | 407,761 | 18 | 115 | 49 | 40 | 13 |
| **Antimicrobial prescribing and stewardship competency framework** | Oct-13 | 6,868 | 3 | 18 | 7 | 12 | 3 |
| **EAAD and WAAW toolkit** | Nov-10 | 9,157 | 2 | Excluded | Excluded | 15 | Excluded |
| **England adapted AWARE** | Nov-13 | N/A | 1 | 0 | 0 | 10 | 0 |
| **ESPAUR report** | Oct-14 | 14,499 | 4 | 53 | 8 | 15 + 50 newspaper articles | 4 |
| **Fingertips AMS portal/data** | Apr-16 | Data not available | 2 | 21 | 19 | 4 | 0 |
| **Intravenous to Oral Switch Criteria (adults)** | Nov-22 | 19,840 | 1 | 5 | 5 | 3 | 0 |
| **Intravenous to Oral Switch Criteria (paediatrics)** | Apr-24 | 1,526 | 0 | 0 | 0 | 0 | 0 |
| **National antimicrobial stewardship surveillance system** | Jan-21 | N/A | 1 | 0 | 0 | 2 | 0 |
| **National Audit Tool for hospitals** | Apr-19 | N/A | 3 | 1 | 1 | 2 | 0 |
| **Secondary care peer-to-peer review tool** | Jan-21 | N/A | 1 | 1 | 0 | 2 | 0 |
| **Start Smart then Focus Toolkit** | Nov-11 | 41,462 | 12 | 247 | 182 | 61 | 13 |

### Online survey

A total of 90 responses were received over a six-week period. Most of the respondents were from acute care providers (n=61, 68%) with pharmacists representing the largest proportion of the respondents (n=44, 49%) Table 5.

**Table 5.**
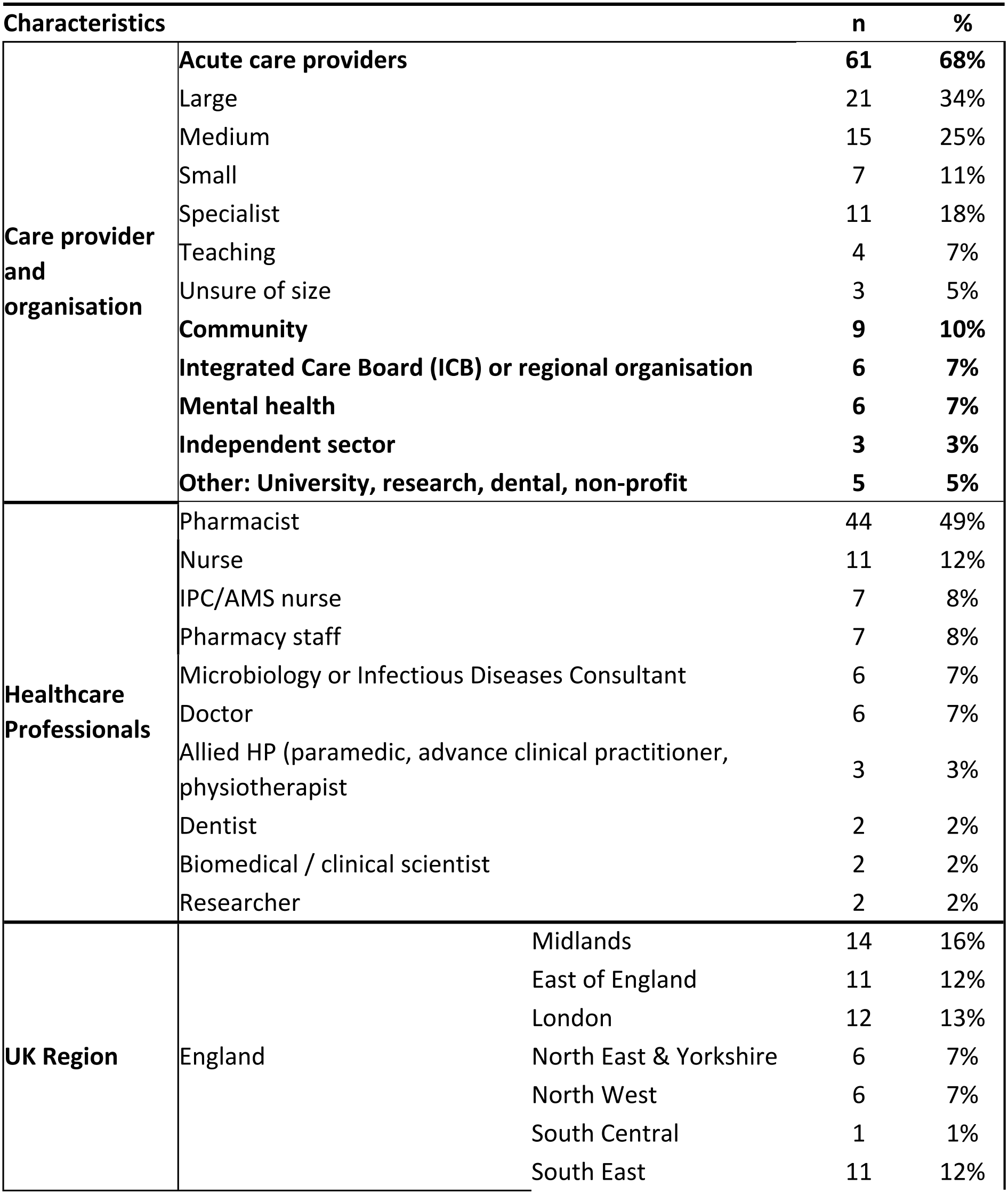
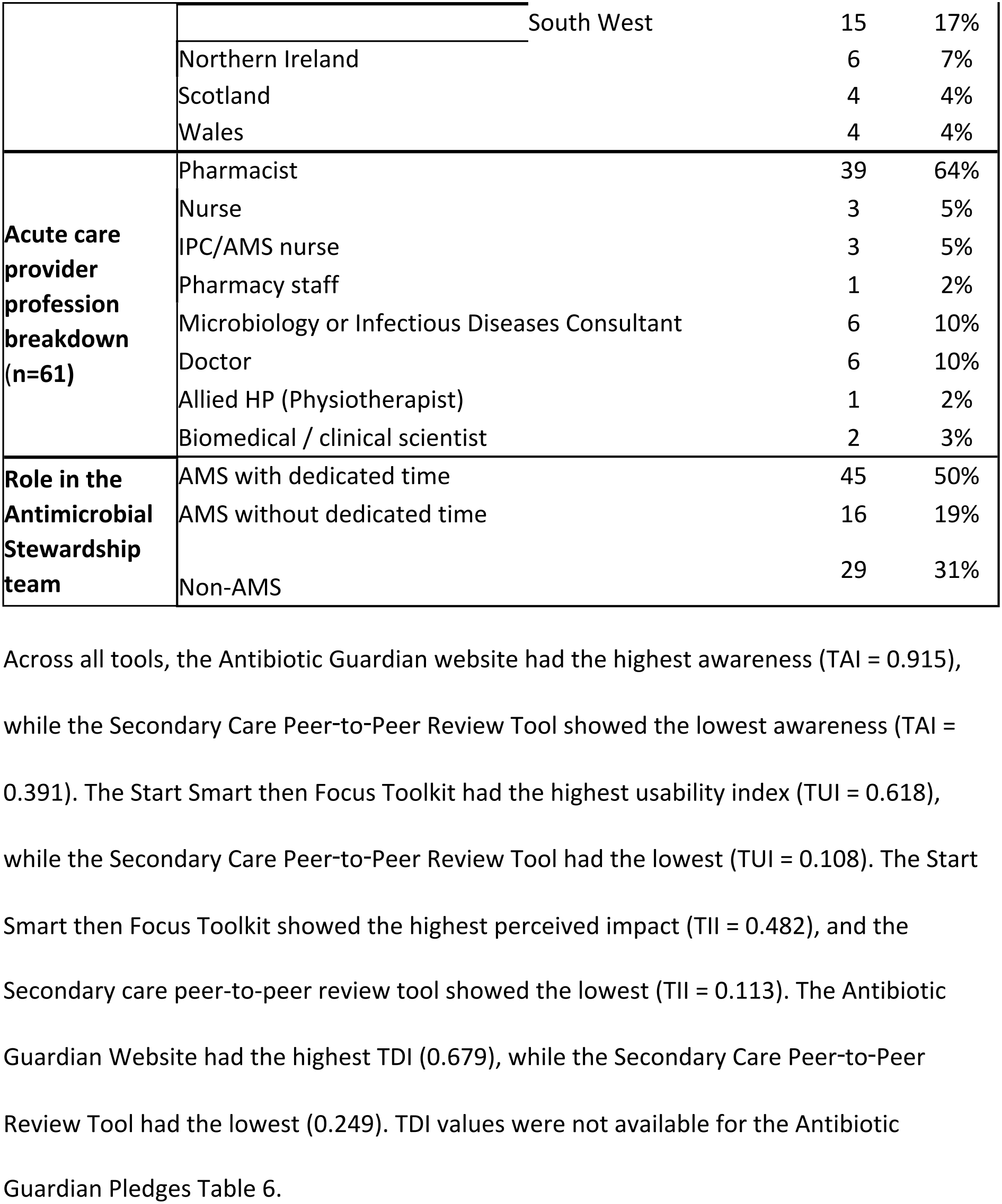
Characteristics of respondents.

Implementation varied across the stewardship tools. The highest levels of implementation were reported for the Start Smart then Focus Toolkit (28 respondents), Intravenous to Oral Switch Criteria (adults) (25), Antibiotic Guardian Pledges (24), EAAD/WAAW toolkit (22), and England adapted AWaRe (21). The lowest levels of implementation were reported for the Secondary care peer-to-peer review tool (2 respondents) and both the Intravenous to Oral Switch Criteria (paediatrics) and National Audit Tool for hospitals (7 respondents each). Measurement of impact on prescribing practice was most commonly reported for the Intravenous to Oral Switch Criteria (adults) (17 respondents), Start Smart then Focus Toolkit (13), and England adapted AWaRe (11 respondents). By comparison, reported measurement of impact was uncommon for several tools, including the ESPAUR report, Antibiotic Guardian website, EAAD/WAAW toolkit, and Antibiotic Guardian Pledges (1 respondent each), and no respondents reported measuring the impact of the Secondary care peer-to-peer review tool.

AMS staff with dedicated time had an ORI approximately 18 percentage points higher than those without dedicated time (0.486 vs 0.304) Table 7.

**Table 6.** Results of the quantitative analysis of the online survey.

|  | **Indices:** range 0–1, where higher values reflect higher awareness, usability, perceived impact or deployment |  |  |  |
|  | **Tool Awareness Index (TAI)** | **Tool Usability Index (TUI)** | **Tool Perceived Impact Index (TII)** | **Tool Deployment Index (TDI)** |
|---|---|---|---|---|
| N* | 90 | 70 | 70 | 90 |
| Start Smart then Focus Toolkit | 0.717 | 0.618 | 0.482 | 0.668 |
| ESPAUR report | 0.663 | 0.404 | 0.351 | 0.534 |
| Antibiotic Guardian Website | 0.915 | 0.443 | 0.186 | 0.679 |
| Antimicrobial prescribing and stewardship competency framework | 0.745 | 0.440 | 0.274 | 0.592 |
| EAAD and WAAW toolkit | 0.688 | 0.525 | 0.394 | 0.606 |
| England adapted AWARE | 0.703 | 0.516 | 0.451 | 0.610 |
| Fingertips AMS portal/data | 0.611 | 0.341 | 0.345 | 0.476 |
| Intravenous to Oral Switch Criteria (adults) | 0.780 | 0.328 | 0.429 | 0.554 |
| Intravenous to Oral Switch Criteria (paediatrics) | 0.643 | 0.158 | 0.263 | 0.400 |
| National Audit Tool for hospitals | 0.500 | 0.124 | 0.186 | 0.312 |
| Secondary care peer-to-peer review tool | 0.391 | 0.108 | 0.113 | 0.249 |
| Antibiotic Guardian Pledges | NA | 0.148 | 0.286 | NA |

\*Total number of respondents excludes participants who did not answer the relevant questions in the survey.

**Table 7.** Results of the quantitative analysis of the online survey by organisation.

|  | **ORI (Q9)** |
|---|---|
| N* | 60 |
| All organisations | 0.410 |
| AMS with dedicated time | 0.486 |
| AMS without dedicated time | 0.304 |
| Non-AMS | 0.402 |

\*Total number of respondents excludes participants who did not answer the relevant questions in the survey. ORI, Organisation Readiness Index; Q, Question.

### Sensitivity Analysis

In the sensitivity analysis respondents that gave no answer to the question were included in the total number of responders. Compared to the main analysis, the highest TUI remained for Start Smart then Focus Toolkit (0.500), and the lowest remained for the Secondary Care Peer-to-Peer Review Tool (0.095). For TII, Intravenous to Oral Switch Criteria (adults) showed the highest score (0.397) closely followed by the Start Smart then Focus Toolkit (0.390), and the Secondary Care Peer-to-Peer Review Tool remained the lowest (0.100). For TDI, the highest value remained for the Antibiotic Guardian Website (0.630), and the lowest remained for the Secondary Care Peer-to-Peer Review Tool (0.243). The highest ORI remained for AMS staff with dedicated time (0.465), and the lowest remained for the non-AMS respondents (0.254).

Full sensitivity analysis are provided in S4 Table.

### Thematic analysis of overall facilitators and barriers

Free-text survey responses relating to the implementation of the twelve national AMS tools were analysed using thematic analysis to identify common barriers and facilitators to their use within participating organisations.

Five overarching themes were identified, leadership support and organisational readiness; time, resources and staff capacity; tool usability, integration and perceived impact; professional culture and behavioural change; and awareness and interpretation. Each theme encompassed both facilitators and barriers influencing implementation Fig 2.

**Fig 2.**
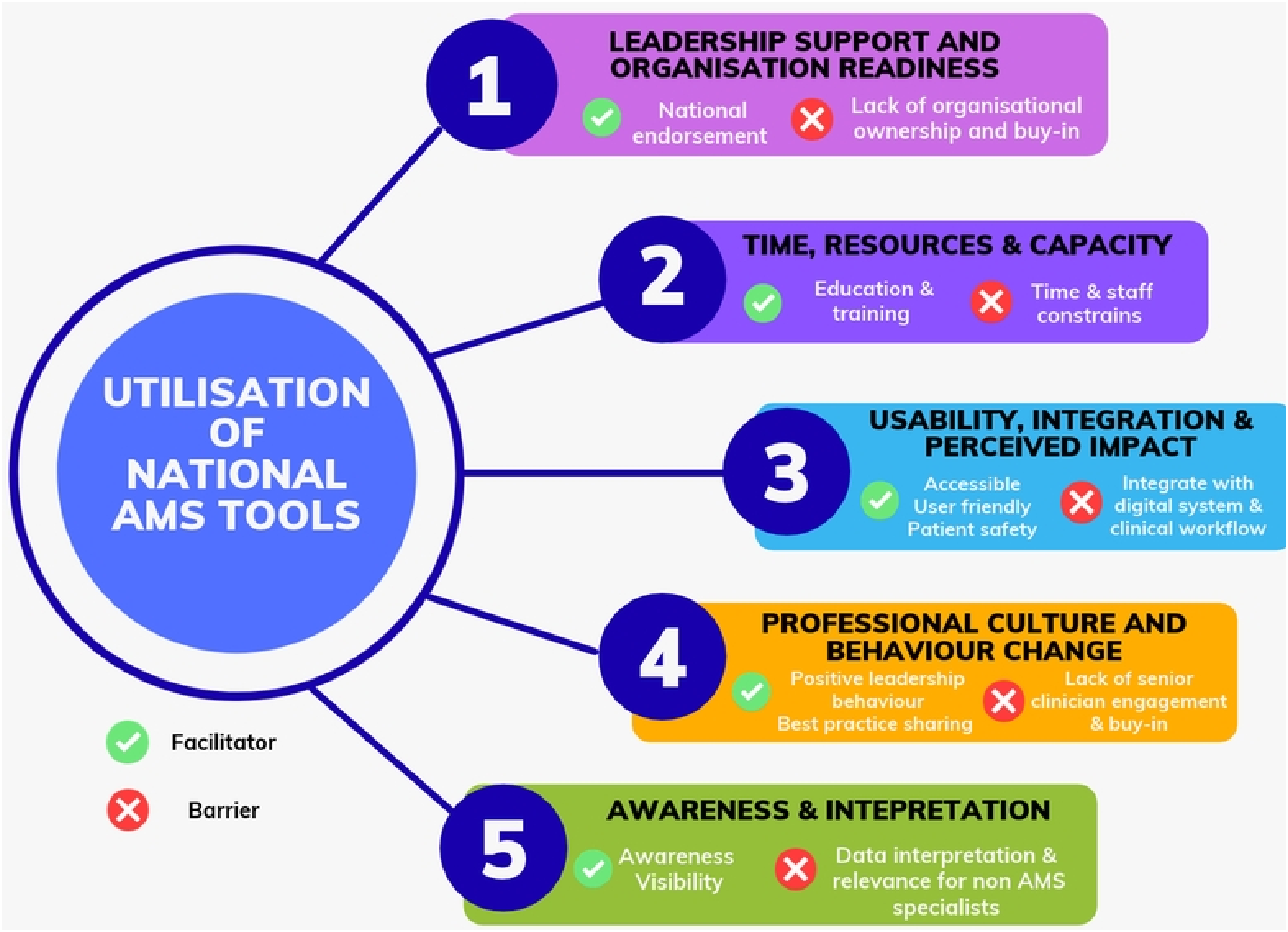
Thematic analysis of facilitators and barriers to using the national AMS tools Quotes of overall facilitators and barriers to the use of the national AMS tools are provided in S5 Table.

#### Theme 1: Leadership support and Organisation readiness

Leadership endorsement was consistently described as one of the key facilitators. Respondents referred to senior-level and executive support and organisation commitment to stewardship. National endorsement of the national AMS tools and inclusion of expert guidance strengthened perceived legitimacy and supported local uptake. Support from the AMS team and designated clinical champions further enabled use. Conversely, limited organisational ownership, low prioritisation of AMS initiatives and limited clinician engagement were identified as barriers to sustained use of the tools. These findings indicate that organisational commitment and visible stewardship leadership shape whether and how tools are used in practice.

#### Theme 2: Time, resources and staff capacity

Time and staffing constraints were the most frequently cited barriers of using the AMS tools. Limited capacity within AMS teams was specifically identified as it restricted their ability to promote and support the implementation of the AMS tools. One respondent specifically mentioned the need for additional funding for recruitment and upskilling pharmacy staff within the AMS team. Where protected time was available to engage with the tools and deliver staff training, use was perceived as more feasible. These findings suggest that time and workforce capacity influence the extent to which tools can be meaningfully integrated into routine practice.

#### Theme 3: Tool usability, integration and perceived impact

Tool usability and accessibility were the most frequently cited facilitators of using the AMS tools. The national AMS tools were described as simple, user-friendly and easy to access. Perceived impact also improved adoption of the tools with respondents highlighting improved patient safety, optimisation of care, and cost efficiencies as important motivators for utilisation. The ability to integrate the AMS tools into existing clinical pathways and systems was identified as both a facilitator and a barrier. Barriers arose when tools were difficult to access or required login. Some respondents described “tool fatigue” in the context of multiple available resources, alongside inconsistency across tools and lack of succinctness.

#### Theme 4: Professional culture and behaviour change

Professional culture and established prescribing behaviours influenced use of AMS tools. Supportive senior clinicians were described as facilitating behaviour change and encouraging use of the AMS tools. Engagement from respected clinical leaders reinforced credibility and supported adoption. However, resistance among some senior clinicians, hierarchical dynamics, and difficulty challenging established practice were described as barriers to using the tools. Fear of treatment failure and challenges in translating stewardship guidance into routine prescribing decisions were also reported. These findings suggest that modifying established professional behaviours remains a crucial determinant of tool use.

#### Theme 5: Awareness and interpretation

Awareness of antimicrobial resistance as a significant clinical problem, along with visibility of the AMS tools within organisations, was identified as a facilitator of tool use. However, some respondents reported variability in awareness of specific AMS tools, particularly among frontline staff. In addition, challenges in interpreting the information especially among non-AMS specialists were described as barriers of utilisation.

Across the five themes, use of AMS tools was shaped by interacting organisational, structural, professional, and individual determinants. Limited time, staffing capacity, and competing clinical priorities were the most frequently cited barriers to use. In contrast, tool usability and accessibility were the most frequently cited facilitators, particularly when AMS tools were well integrated within existing workflow and demonstrated clear patient safety benefits. Leadership endorsement and national legitimacy further supported engagement with the tools. These findings highlight the multi-level influences affecting use of multiple AMS tools within healthcare organisations.

### National AMS tools self-reported use and impact

Free-text responses describing examples of how the AMS tools were being used and have influenced prescribing behaviour or practice were analysed collectively for responses that were not attributable to specific tools. Tool specific examples are summarised in Table 8.

**Table 8.** Facilitators, barriers and example of changes in prescribing behaviour or practice for each national AMS tool. NB: Themes are presented in descending order of frequency, with the most reported theme listed first. Themes reported by 50% or more of responses are in bold

| **Tool/resource** | **Facilitators** | **Barriers** | **Example of how the AMS tools have been used and changed prescribing behaviour or practice** |
|---|---|---|---|
| Antibiotic Guardian | ● **Accessibility and ease of engagement**<br>● WAAW<br>● Knowledge mobilisation and communication<br>● Best practice sharing | ● Time and workload<br>● Lack of awareness and visibility, especially amongst some groups e.g. non-infection specialists and patients<br>● Lack of engagement and buy-In<br>● Relevance | “….training and continuous awareness of AMR”<br>“ I end all my teaching sessions asking people to make a pledge as an antibiotic guardian …” |
| Antimicrobial prescribing and stewardship (APS) competency framework | ● Educational and Training value<br>● Reflective Learning, professional development and benchmarking | ● Time and capacity<br>● Non-mandatory<br>● Lack of awareness<br>● Engagement and behaviour change | “…. benchmarking to identify learning needs” |
|  | ● Accessibility and Clarity | ● Format, structure and applicability |  |
| EAAD and WAAW toolkit | ● **WAAW campaign and awareness raising**<br>● Accessibility and ease of use<br>● Resource availability | ● Publication timing and format<br>● Time and capacity<br>● Awareness and organisation buy-in<br>● Seasonal use | “….utilised every year to plan activities within the trust but also to collaborate with regional team for joint activities.” |
| England adapted AWaRe | ● Accessibility and ease of use<br>● Guideline development and review<br>● Monitoring, reporting and governance<br>● Standardisation and national alignment | ● Time and resources (specifically accessibility of medicines and financial implications)<br>● Lack of awareness and organisational buy-in<br>● Behaviour change<br>● Clinical relevance and local context | “….drive change in our empirical prescribing practice, particularly in CAP (changing clarithromycin to doxy for equivalent empirical cover)”<br>“….empirical oral switch from intravenous that align with the ACCESS group”<br>“….driving need for a penicillin allergy de-labelling service”<br>“….refine guideline to include more Access antibiotics.” |
|  |  | ● Formatting and conflict with colour coding with penicillin allergy |  |
| ESPAUR report | ● Accessibility<br>● Availability of resistance data<br>● Informing guideline updates<br>● Education and training | ● **The length of the report**<br>● Awareness<br>● Granularity of data with preference for use of local data sets<br>● Time and resource to read, interpret and define actionable content | “….raising awareness of consumption and resistance patterns”<br>“….provide benchmarking data for local key performance indicators”<br>“….support antibiotic policies”<br>“……incorporates information from to local reporting” |
| Fingertips AMS portal/data | ● Benchmarking locally, regionally and nationally<br>● Accessibility and ease of use | ● Difficult to navigate and complexity in use<br>● Data timeliness<br>● Lack of awareness | “….reduce Tazocin and Meropenem prescribing..”<br>“Using comparison data on carbapenems …able to persuade clinicians ….to reduce meropenem consumption.<br>“….steps are taken to improve the position e.g. with piptazobactam use.” |
|  | ● Stewardship, governance and reporting | ● Time and resources<br>● Interpretation of data by non specialist |  |
| Intravenous to Oral Switch (IVOS) Criteria (adults) | ● Accessibility and easy to use<br>● Incentivisation and leadership support through Commissioning for quality and innovation (CQUIN) schemes 22/23 and 23/24<br>● Training and promotion of the tool<br>● Ownership by non-medical staff | ● Training and confidence to apply to practice<br>● Time, resources and incentive<br>● Lack of awareness of the tool<br>● Behaviour change | “We have used it for teaching particular with nurse teaching as they are in the prime position to identify IVOS”<br>“IV to oral switch is very useful and has improved our practice.”<br>“We have used the IVOS decision aid to develop a nurse led IV to oral switch prompt and showed not only reduction in IV usage but also increase of stopping antibiotic at review.<br>“We have implemented the IV to Oral switch tool for adults at the Trust. We have seen improvement in our IV to Oral switch rate, with reduced total IV antibiotic consumption as well.”<br>“With regards to IVOS we have implemented a variation of the UKHSA IVOS tool and have embedded auditing compliance within our AMS audits which are completed by specialties, within those audits we ask that those completing the audit assess against the IVOS criteria.”<br>“We have inbuilt 48 hour reviews at the point of prescribing for all IV antibiotics on our EPMA system.” |
| Intravenous to Oral Switch (IVOS) Criteria (paediatrics) | ● Accessibility and easy to use<br>● Incentivisation through CQUINs which required | ● Lack of awareness of the tool<br>● Resistance to change and |  |
|  | leadership support<br>● Stewardship activities including guidelines and ward rounds<br>● Audit and education | clinician engagement<br>● Time and resources<br>● Small patient population locally |  |
| National Audit Tool for hospitals* | ● Assessment of stewardship practices and progress reporting | ● **Awareness**<br>● Time<br>● Resources |  |
| Secondary care peer-to-peer review tool* | ● **Antimicrobial network**<br>● Sharing of best practice | ● **Awareness**<br>● Time and resources<br>● Access to relevant peer network | “…. identify areas of best practice at another trust and implement this locally. I found the process very beneficial.” |
| Start Smart then Focus (SSTF) Toolkit | ● **Accessibility and ease to use**<br>● Audit standards align with tool | ● Time and resources<br>● Lack of awareness | “Start Smart then Focus audits are undertaken twice a year. Action plans devised focusing on findings and improvements required.”<br>“….has been a core component of AMS program locally”<br>“easy to reference the start SMART tools and get others to use them when Abx are being prescribed.” |
|  | ● Integration into routine AMS practices (guidelines, policies and AMS ward rounds)<br>● Education and training<br>● National endorsement | ● Behaviour change and clinical engagement<br>● Applicability and clinical relevance | “….significantly influenced prescribing behaviour by encouraging prescribers to review antimicrobial therapy within 48-72 hours and make a conscious decision to stop, switch, or continue treatment based on clinical assessment and microbiological results. In practice, this has led to a measurable reduction in unnecessary broad-spectrum antibiotic use and a shift towards narrower, targeted therapies.”<br>“used to develop the hospital policy, implement requirements on the drug chart (NB difficult to replicate in EPMA form) and develop audit tools / standards”<br>“….ensuring an AMS committee is in place, the prescribing audits and IV review information has shaped our AMS strategy. This influences senior leadership to implement some of the AMS governance activities in particular”<br>“….forms the basis of the structure to our prudent antimicrobial prescribing guidance. We have also incorporated aspects of the start smart then focus within our EPMA system so that we mandate that indications and durations are added, all IVs and all orals have. we measure compliance with stop/review and indications as part of our audits.” |

\*Tool received a low number of responses; findings should be interpreted with caution

Overall, respondents described using these tools to support guideline development, education and training and audits to inform stewardship activities. This has reportedly led to reductions in antimicrobial prescribing and improved documentation of indication. Several responses indicated that the tools provided a structured framework to guideline development and support alignment with national priorities. This has been used in reports to AMS group meetings and AMS programme review to organisation executives Box 1.

#### Box 1. Example quote from respondents on how the national AMS tools are being used and impact

“We are a mental health trust – so I and the Independent Pharmacy Contractors Network (IPCN) access these tools and use them where relevant to raise awareness, plan, implement and monitor change in practice. We use them to update our policies and guidelines Trust wide and for specific cases. We are often liaising with Acute Trust Micro/AMS colleagues.” **– Pharmacist in Mental Health hospital**

“Ensured we really challenge AMS and overuse of antimicrobials” **-Paramedic from independent sector**

“A lot of the tools for data are used for report writing to inform the executive team though the lag in the reporting of the data can make it difficult to explain alongside other data sources.” **– Pharmacist in Acute hospital**

“All guidelines have been updated with information from the tools, local reporting incorporates any information from the tools (ESPAUR report), grand rounds and teaching for all healthcare professionals have information from the tools, audits and QIPs are tailored to the tools, review of the information within the tools are regularly reviewed at AMS group meetings and annually in the AMS programme review and local priorities and objectives set.” **– Pharmacist in Acute hospital**

“The tools are promoted by the Outpatient Parenteral Antimicrobial Therapy (OPAT) team when referred patients or reviewing patients to help the AMS agenda.” **-OPAT nurse in community setting**

“We have seen a reduction in the number of antimicrobials prescribed, and an increase in evidence for infection being documented.” **-Pharmacist in Mental Health hospital**

“Developing guidelines for audit and feedback, education, reduction in usage and inappropriate prescribing” **-Pharmacist in Acute hospital**

“Provides a framework to work towards and shape your own hospital practice.” **-Pharmacist in Acute hospital**

Specifically, for the ESPAUR report, respondents reported using it primarily for education and training, raising awareness of AMR, benchmarking national versus local consumption and resistance data, supporting AMS reporting, and informing guideline updates and strategic planning. The report influenced practice by prompting changes in empirical antibiotic choices, guiding policy review, identifying priority areas for improvement, and informing local AMS objectives and decision-making. An additional use identified from the examples are visualisation where respondents use the ESPAUR infographics and graphs for education and training and reporting purposes.

### Thematic analysis of tool specific facilitators, barriers and example of impact

Facilitators and barriers were also collected separately for each individual tool. However, these questions were optional hence the number of responses varied across tools. Across the tools similar themes were reported as facilitators including accessibility or ease of use apart from the national audit tool for hospitals and secondary care peer-to-peer review tool. The national audit tool and the secondary care peer to peer review tool received fewer responses in comparison to other tools. This is consistent with the qualitative analysis indicating lower awareness of these tools, with several respondents reporting awareness as a barrier. Common barriers included time and resource constraints with respondents frequently reporting competing priorities, limited staffing capacity and time to engage with tools. Awareness of the tools was also a recurring barrier. Tool specific facilitators, barriers and examples of impact are summarised in Table 8.

### Triangulating findings from survey data and literature and content analysis

Amongst the tools, the SSTF, Antibiotic Guardian website and APS competency framework had the most evidence of impact in the scoping review and were also associated with higher awareness and usability among AMS specialists. In contrast, the National Audit Tool and Peer-to-Peer Review Tool had the lowest levels of awareness, usability, and perceived impact among respondents. These findings mirrored the scoping review suggesting a relationship between awareness, uptake, and impact Table 9.

**Table 9:** Heatmap of triangulating findings from survey data and literature and content analysis. NB: The top 5 rated /evidenced tools are displayed using the darkest colours, while subsequent tools are presented in progressively lighter shades corresponding to decreasing rank.

| **National AMS tools** | **Survey data** |  |  |  | **literature review and content analysis** |  |
|  | **Awareness** | **Utilisation** | **Deployment** | **Perceived impact** | **Evidence of use in hospitals** | **Evidence of UK impact** |
|---|---|---|---|---|---|---|
| Start Smart then Focus Toolkit |  |  |  |  |  |  |
| ESPAUR report |  |  |  |  |  |  |
| Antibiotic Guardian Website |  |  |  |  |  |  |
| Antimicrobial prescribing and stewardship competency framework |  |  |  |  |  |  |
| EAAD and WAAW toolkit* |  |  |  |  | EXCLUDED |  |
| England adapted AWaRe |  |  |  |  |  |  |
| Fingertips AMS portal/data |  |  |  |  |  |  |
| Intravenous to Oral Switch Criteria (adults) |  |  |  |  |  |  |
| Intravenous to Oral Switch Criteria (paediatrics) |  |  |  |  |  |  |
| National Audit Tool for hospitals |  |  |  |  |  |  |
| Secondary care peer-to-peer review tool |  |  |  |  |  |  |
| Antibiotic Guardian Pledges* |  |  |  |  | EXCLUDED | EXCLUDED |
| National antimicrobial stewardship surveillance system* | EXCLUDED | EXCLUDED | EXCLUDED | EXCLUDED |  |  |

\*The EAAD/WAAW toolkit were excluded due to difficulties with the search terms and the National antimicrobial stewardship surveillance system was replaced with the Antibiotic Guardian pledges in the survey data.

## Discussion

From the literature review and content analysis we identified evidence that the tools developed by UKHSA to support AMS in hospitals or to support multiple health sectors in the United Kingdom have had a wide-ranging impact. There is evidence of their use in hospitals in England and the devolved nations, and evidence of impact in the UK, informing guidance and recommendations from UK organisations such as NICE, Royal Colleges, charities and Thinktank organisations. They are referenced and have informed UK and devolved nation strategies and policies to reduce AMR, including the UK AMR national action plans and One Health reports. There is also evidence of international impact, with countries worldwide, using, adapting and referencing the tools as good practice examples (Complete references for each of these are provided in S3 table). Some tools have more evidence of impact than others, particularly those that are available on government websites such as the SSTF guidance. Those that are less available such as the National audit tool, or the more recently published Paediatric IVOS criteria had less evidence of impact.

As part of a broader mixed-methods process evaluation, the online survey represents one strand of evidence within a triangulated assessment of national AMS tools in hospitals in the UK. The findings presented here are not intended as definitive measures of effectiveness, but rather to complement the literature review and qualitative findings by providing comparative insight into awareness, perceived usability, perceived impact, and organisational readiness from the perspective of the AMS workforce.

Due to the anonymous nature of the survey, participating organisations could not be identified. However, responses were received from all regions of the UK and a wide range of professionals and sectors Table 5. The survey findings broadly mirrored those of the scoping review, with tools demonstrating higher awareness, utilisation, deployment and perceived impact generally also showing stronger evidence of use and national impact. The SSTF toolkit consistently ranked highly across all indexes and demonstrated the strongest evidence of national impact identified in the scoping review. Similarly, the AG campaign and APS demonstrated high awareness, utilisation and deployment alongside evidence of national impact, although its perceived impact was comparatively lower. These findings are further supported by a recent assessment of the APS competency framework implementation, in which the SSTF toolkit and AG campaign were among the most frequently referenced UKHSA AMS resources incorporated into multi-professional prescribing curricula across UK higher education institutions [33]. Conversely, the National Audit Tool and the Secondary Care Peer-to-Peer Review Tool consistently ranked lower across the indexes and the evidence of impact. Together, these findings suggest that tools with greater visibility and uptake are more likely to demonstrate impact.

The variability observed across tools between awareness, usability, perceived impact, and overall adoption is likely reflecting their intended purpose and target audience. Tools embedded within routine clinical workflows particularly SSTF and the UK-adapted AWaRe classification demonstrated consistently high awareness, utilisation, deployment, and perceived impact, reflecting their direct application to prescribing decisions and patient management. In contrast, surveillance and data resources, such as Fingertips and the National Audit Tool are primarily designed to provide information that requires interpretation to identify areas of improvement and action plan development rather than directly supporting individual prescribing decisions. Similarly, benchmarking resources such as the Secondary Care Peer-to-Peer Review Tool, are intended to facilitate organisations performance review and trigger quality improvement initiatives. Their implementation therefore occurs over a longer timescale and may require interpretation of data, stakeholder engagement, organisational buy-in, and resources to translate findings into change. Consequently, these tools would not necessarily be expected to achieve the same levels of routine utilisation as tools that can be applied during individual patient encounters. Their optimal use may also require greater dedicated AMS capacity, providing further context for the importance of protected time and staff resources identified through the thematic analysis.

Educational and awareness-focused resources showed a more mixed pattern. The APS competency framework and Antibiotic Guardian website both demonstrated high awareness, utilisation, and deployment but comparatively lower perceived impact among survey respondents, despite evidence of wider use and impact identified through the scoping review. Their influence may be less immediately visible to individual AMS specialists where benefits are realised through workforce development, education, public awareness, or behaviour change over time. This is consistent with the wider literature highlighting the challenges of evaluating the impact and outcomes of health communication campaigns, where direct effects are often difficult to attribute [34]. However, the literature review and content analysis identified wider evidence of impact that was not necessarily captured through end-user perceptions alone, demonstrating the value of the mixed-method approach in assessing different dimensions of impact. Notably, the WAAW toolkit performed relatively strongly across all four survey indexes which may reflect its practical design as a ready-to-use resource for healthcare professionals to support local awareness activities. As this tool was excluded from the Policy commons grey literature search the impact of this tool may have been underestimated in the literature review. Although the direct impact of awareness-raising resources may be difficult to quantify, they contribute to increasing public awareness of AMR, a key priority of the UK five-year AMR National Action Plan and may help create a more informed and receptive patient population in which stewardship messages can be reinforced during clinical encounters. However, awareness of these resources among AMS specialists does not necessarily reflect awareness or uptake across all clinicians.

Furthermore, among survey respondents, clinical stewardship tools such as SSTF, the adult IVOS criteria, and the UK-adapted AWaRe classification were more commonly reported as both implemented and measured at organisation level, whereas awareness and engagement resources such as Antibiotic Guardian and the WAAW toolkit were widely implemented but less frequently subject to formal organisational evaluation. This may reflect differences in how readily outcomes can be defined, attributed, and measured, particularly for interventions intended to influence awareness and behaviour across broad populations.

Perceived impact scores were generally lower than awareness and usability scores across all tools. This finding is consistent with implementation science frameworks, which distinguish proximal implementation outcomes, such as awareness, acceptability, feasibility and adoption, from downstream service and clinical impacts that are often more difficult to observe and evaluate in practice [28]. In this study, the literature review and content analysis identified substantial evidence of system-level and policy-level impact for several tools, particularly the Start Smart then Focus Toolkit, ESPAUR, and Antibiotic Guardian, while the survey captured how such influence is perceived within organisations. Together, these findings underscore the value of triangulating subjective perceptions with documentary and qualitative evidence when evaluating complex national interventions [35].

Organisational readiness emerged as a consistent determinant of tool use across all components of the evaluation. Higher readiness among respondents with dedicated AMS time, combined with qualitative reports of time pressures, limited staffing, and variable leadership support, highlights the importance of organisational capacity in shaping implementation. This is in line with the recently published Planning the AMS workforce: a practical guide for hospitals and integrated care boards guidance which outlines the capacity needed for hospitals to deliver high-and-medium priority AMS [36]. Lower adoption of more resource-intensive tools, such as audit-based and peer-review mechanisms, likely reflects structural constraints rather than limited perceived value. Overall, this evaluation indicates that while national AMS tools have achieved substantial reach and policy influence, their effective use in practice is shaped by usability, workflow integration, and organisational readiness. Strengthening implementation support and capacity will be essential to maximise their sustained impact.

Sensitivity analyses, which included participants who did not answer the relevant survey questions, had little impact on the calculated indices and did not alter the overall patterns observed across stewardship tools or organisation types (S4 Table).

These quantitative findings closely aligned with thematic analysis qualitative results, where ease of access, clinical relevance, and integration into existing governance and prescribing processes were consistently identified as facilitators. This convergence supports evidence from implementation research highlighting the importance of feasibility, usability, and compatibility with local workflows in driving uptake and sustained use [37, 38]. Across several tools, implementation and use were often supported by antimicrobial stewardship teams, specifically pharmacy staff, particularly in relation to audit, reporting, and guideline-related activities.

The convergence of findings across the survey, literature review and content analysis, and thematic analysis strengthens confidence in these conclusions. While the survey demonstrated associations between awareness, utilisation, deployment, and perceived impact, the scoping review provided objective evidence of national impact, and the thematic analysis explained the organisational and behavioural factors influencing implementation. Together, these complementary findings demonstrate that successful implementation depends not only on effective AMS tools but also on the organisational capacity and leadership required to support their adoption into routine practice.

A key strength of this study was the application of the Centers for Disease Control and Prevention (CDC) Framework for Program Evaluation in Public Health. Using this framework allowed us to take a structured and systematic approach, for example by engaging AMS specialists as key stakeholders, integrating multiple sources of evidence, triangulating quantitative and qualitative findings, and translating the results into practical recommendations [23]. Use of the framework also enabled assessment of not only the impact of the 12 national AMS tools but also the broader contextual factors influencing their adoption and use in practice. Consistent with this principle, the study findings have informed several updates, including the development of an extended summary for the ESPAUR programme, a government webpage consisting of 12 national AMS tools to improve accessibility and feedback to the Fingertips development team to inform ongoing redevelopment of the platform. These outputs demonstrate how the evaluation has extended beyond knowledge generation to contribute directly to inform the update of existing AMS tools. Use of the framework therefore provided a practical model for the ongoing evaluation of national AMS resources and supported evidence-informed approaches to future AMS tool development, dissemination, implementation, and evaluation.

Furthermore, this study was its mixed-method design, which facilitated methodological and data triangulation. This enables findings to be corroborated across different forms of evidence, providing a more comprehensive understanding of awareness, implementation and impact of national AMS tools. An additional analytical strength was the development and application of novel indices to assess tool awareness, usability, deployment, perceived impact and organisation readiness.

Some key recommendations arising from this study is the greater digital integration of national AMS tools within existing clinical systems and workflows in line with the digital framework of AMS [39]. In addition, investment in staff and resources are equally important given that organisations with dedicated AMS personnel and protected stewardship time demonstrated organisational readiness scores approximately 18 percentage points higher than those without such resources.

## Limitations

Several limitations should be considered when interpreting these findings. The anonymous survey design prevented confirmation of the number of NHS care providers represented and precluded organisation-level analyses. Findings relating to awareness, utilisation, and perceived impact were self-reported and may therefore be subject to recall, response, and social desirability biases. The literature review and content analysis relied on publicly available evidence and may not have captured unpublished evaluations or locally reported impacts. The WAAW toolkit was excluded from policy common search due to difficulties with search terms therefore may have underestimated the impact the tool.

As a cross-sectional study, the findings represent a snapshot in time and cannot establish temporal or causal relationships between awareness, implementation, organisational readiness, and impact.

## Conclusion

To our knowledge, this is the first evaluation to assess the national hospitals AMS tools collectively, providing insight into both their individual performance and the factors influencing their implementation across the wider stewardship programme.

To optimise AMS initiatives in response to the UK NAP, a combination of high frequency, quick applicability (clinical tools) and low frequency, with more individualised data-driven quality improvement work to drive organisational impact (peer review) are key. However, dedicated time is needed, perhaps through incentivisation, to implement and assess the impact of AMS tools that are designed to be used over a longer period of time.

Overall, this mixed-method approach provides a comprehensive and practical framework for evaluating AMS resources and will inform ongoing updates to national AMS tools for use in hospitals in the United Kingdom.

## Data Availability

The minimal data set for the literature and content analysis, calculation of the indices as well as the survey responses have been uploaded as supporting information

## Acknowledgement

We acknowledge the contribution of all the AMS specialists who participated in the survey. We are also grateful to the stakeholders and expert reviewers who provided peer review and valuable feedback on the study design, analysis, and reporting.

D.A.-O.’s research activities are supported by NIHR Senior Clinical and Practitioner Award (NIHR304553). The views expressed are those of the contributors and not necessarily those of the National Institute for Health and Care Research or the Department of Health and Social Care.

## Supporting information

S1 Appendix. Anonymous online survey.

S2 Table. Summary table of analysis plan for calculating indices.

S3 Table. Included articles from literature review.

S4 Table. Sensitivity analysis.

S5 Table. Quotes of overall facilitators and barriers to the use of national AMS tools.

